# Proteomic analysis of cerebral spinal fluid identifies distinct markers of brain and leptomeningeal metastasis progression

**DOI:** 10.64898/2026.12.12.26370311

**Authors:** Savannah E. Kandigian, Barbora Salovska, Yi Di, Adriana Soto, Darin Dolezal, Anna Arnal-Estape, Stephanie Cheok, Sampada Chande, Nicholas A. Blondin, Veronica L. Chiang, Yansheng Liu, Don X. Nguyen

**Author notes:** Co-corresponding authors. Yansheng Liu, Yale University School of Medicine Department of Pharmacology Cancer Biology Institute, ABC 371C 840 West Campus Drive, West Haven, CT, 06516, U.S.A., Don X. Nguyen, Yale University School of Medicine Department of Pathology, Brady Memorial Laboratory, P.O. Box 208023, New Haven, CT, 06520-8023, U.S.A. These authors contributed equally to this work (Savannah E. Kandigian, Barbora Salovska).

## Abstract

Differential diagnosis and prognosis of central nervous system (CNS) metastases, whether in the brain parenchyma or leptomeninges, is a clinical challenge. Biofluid protein levels span a wide quantitative dynamic range and may capture the heterogeneity of CNS metastases. Here, we performed proteomic analysis of paired cerebrospinal fluid (CSF) and plasma from patients with solid cancers and CNS metastases. Specifically, we combined data-independent acquisition liquid chromatography–mass spectrometry (DIA-MS) and antibody-based Luminex assays. DIA-MS discovered numerous CNS metastasis–associated proteins involved in extracellular matrix remodeling and cell adhesion to be detected in the CSF. Luminex improved the quantification of low-abundance secreted proteins and also validated CSF levels of SERPINE1, TIMP1, MMP7, and ICAM1 as markers of leptomeningeal infiltration. In contrast, paired plasma proteomes did not distinguish CNS metastasis subtypes. These findings demonstrate the potential impact of applying CSF proteomics for the surveillance of patients at risk for brain or leptomeningeal metastasis.

## Introduction

Brain metastases contribute to mortality in over 100,000 cancer patients per year in the US ^1^. The most common cancer types associated with development of brain metastasis are lung cancer, melanoma, breast cancer, and renal cell carcinoma ^2^. The incidence of brain metastasis after treatment is also rising across tumors types, including those with a historical low rate of CNS metastasis such as colorectal ^3^ and prostate cancer ^4,5^. Previously, a diagnosis of brain metastasis was associated with disparities in access to care, exclusion from clinical trials, and high morbidity. Despite these remaining challenges, patients with brain metastasis from solid tumors also have a wide range of clinical outcomes ^6^. One major factor influencing their treatment and prognosis is the presence of concomitant or subsequent metastases in other regions within or near the central nervous system (CNS). Metastases not only appear in the brain parenchyma, but also invade the spinal cord, meningeal layers, including the subarachnoid and dura mater, as well as the cerebrospinal fluid (CSF). While precise diagnosis of CNS metastasis subtypes remains challenging ^7^, the frequencies of leptomeningeal metastasis (LM) and pachymeningeal/dural metastasis (DM) in patients with advanced solid tumors are approximately 10% and 4-9% respectively, with higher incidences reported in particular cancer subtypes ^7–10^. As compared to patients with brain parenchymal metastases, those with LM have higher morbidity and poorer survival ^10^, while the outcome for DM is more variable ^9,11^. Patients with brain metastasis can also develop LM or DM over the course of their disease. Approximately 60% of patients with LM have a history of parenchymal metastasis, and parenchymal tumor location and surgical resection may influence LM and DM risk ^12–14^. In a recent multicenter cohort study, 77.7% of patients with non-small cell lung cancer (NSCLC) and LM did not present with LM at the time of advanced diagnosis but progressed to LM after receiving systemic treatment ^10^. This highlights the need for personalized surveillance to accompany therapeutic advances in this high-risk patient population.

The diagnosis and management of brain metastases remain challenging for several reasons. Firstly, diagnostic biopsies from CNS tissue is rarely performed due to a concern for increased morbidity. Second, routine magnetic resonance imaging (MRI) or computed tomography (CT) scans result in high inter-rater variability in diagnosis and do not always distinguish between non-malignant conditions and CNS metastases ^15,16^. Several studies have stratified brain metastasis based on tumor tissue surgically resected or biopsied from the brain ^17–19^. However, patients with asymptomatic brain metastasis, more diffuse parenchymal disease, or LM, are less likely to undergo tissue biopsies. Alternatively, the collection of CSF and plasma is less invasive and potentially amenable to longitudinal measurement of biomarkers to monitor treatment response and disease progression ^20^. While CSF cytology is the gold standard for a definitive LM diagnosis, it is subject to high false negative rates of tumor cell detection ^21^. Other CSF cell capture approaches are still in development ^22–25^. Alternatively, bespoke or untargeted sequencing of cell free tumor DNA (ctDNA) from the CSF has been shown to capture the molecular features of brain metastasis tissue ^26,27^, correlates with intracranial response ^28^ and increases the sensitivity of detecting LM across multiple cancer types ^29–32^.

In contrast to ctDNA mutational profiling, relatively few studies have investigated the liquid biopsy proteomes of patients with CNS metastases ^33,34^. Proteins in biofluids have a wider quantitative dynamic range and their levels may better reflect the collective state of malignant cells, the immune microenvironment, and host tissue response, therefore providing complementary biological and clinical information. Traditional proteomic methods face common analytical, operational, and biological challenges when analyzing complex biospecimens ^35,36^. We previously developed analytical pipelines utilizing data-independent-acquisition liquid chromatography-mass spectrometry (DIA-MS), a more robust approach for a sensitive, reproducible, and scalable profiling of proteins in human tissues and liquid biopsies ^37,38^. LC-MS is a powerful tool for the discovery of novel potential diagnostic and prognostic biomarkers. However, in the context of the plasma proteome, it is relatively less well suited to the quantification of low-abundance analytes, as well as to direct translation into the clinic, as compared to antibody-capture based approaches ^39^.

Here, we combine DIA-MS-based discovery proteomics and targeted quantification of low-abundance cytokines and growth factors to compare the CSF and plasma from patients with CNS metastasis. Our integrated analysis provides novel insight into the biological heterogeneity of CNS metastases and identifies putative protein biomarkers of LM.

## RESULTS

### Liquid Biopsies from Patients with CNS metastasis

To study the proteome of CNS metastasis, CSF was collected from patients with CNS metastases (N=109) that were undergoing either lumbar punctures (for suspected or known LM), brain biopsies, and/or craniotomy for intraparenchymal metastases (**Fig. 1A**). Paired blood samples, collected at the same time as the CSF draw, were collected when possible (CNS metastases N= 93, controls N=25). Patients with intraparenchymal metastasis alone (IP) were identified based on tumor histology and MRI imaging. Patients with leptomeningeal metastasis (LM) were confirmed by detection of tumor cells using CSF cytology. Metastasis with pachymeningeal invasion or dural involvement (DM) was further determined via presence of dural tissue on the resected craniotomy tissue as well as intra-operative notes indicating adherence to the dura. Non-malignant control CSF (N=21) was acquired via lumbar puncture from patients with CSF leak and normal pressure hydrocephalus, as well as healthy donors. Cells and cell debris were removed via centrifugation. 63 cases with NSCLC (N=37 CSF and N=30 plasma) were initially profiled via mass spectrometry to assess global proteomic changes (**Fig. 1B**). A larger, partially overlapping cohort of 213 samples (N=110 CSF and N=103 plasma) from patients with a wider range of primary tumors underwent targeted analysis of 121 analytes via Luminex antibody-based absolute quantification (**Fig. 1B**). Demographic and clinical characteristics of the patients are provided in **Table 1**.

**Figure 1.**
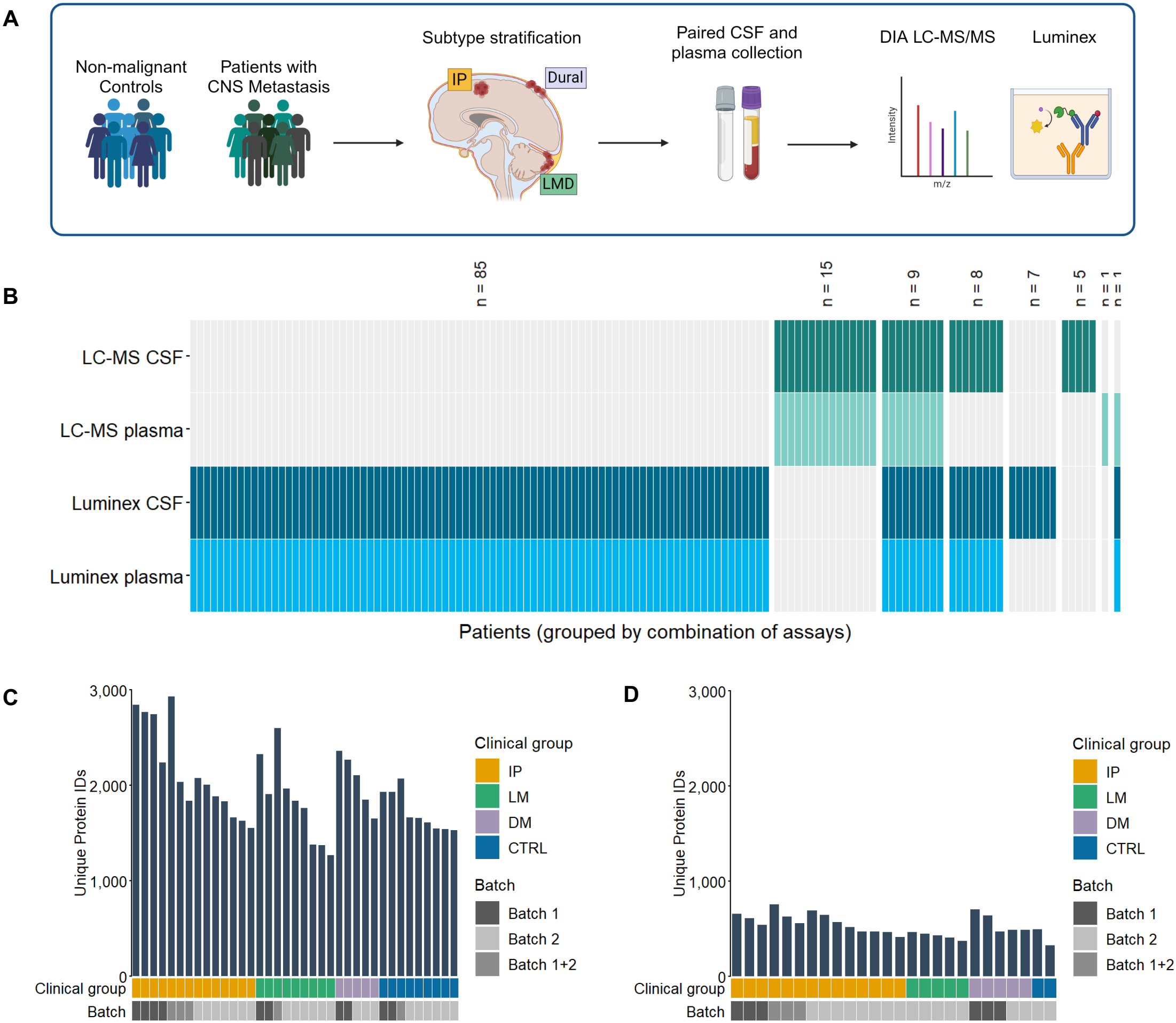
Proteomic profiling of liquid biopsy samples from patients with central nervous system metastases and non-malignant controls. **A:** Schematic of study design. **B:** Number of unique cases profiled via DIA-MS or Luminex, sampled from CSF or plasma. **C:** Bar graph showing the number of unique proteins detected in each CSF sample assayed via DIA-MS. **D:** Bar graph showing the number of unique proteins detected in each plasma sample assayed via DIA-MS. Clinical cases are grouped as: IP=intraparenchymal metastasis, DM=Dural/Pachymeningeal metastasis, LM=leptomeningeal metastasis, CTRL=non-malignant control, with samples analyzed across 2 batches.

**Table 1.** Patient demographics and clinical covariates for DIA-MS and Luminex studies.

| **Characteristic** |  | **Whole cohort** | **LC-MS** | **Luminex** |
|---|---|---|---|---|
| **Unique patients** |  | Unique N=131 | Unique N=39 | Unique N=110 |
| **Samples assayed** | CSF | 130 (99%) | 37 (95%) | 110 (100%) |
|  | Blood (matched to CSF) | 118 (90%) | 24 (62%) | 103 (94%) |
|  | Blood (unmatched) | 1 (1%) | 2 (5%) | 0 (0%) |
| **Sex** | Male | 49 (37%) | 19 (49%) | 37 (34%) |
|  | Female | 82 (63%) | 20 (51%) | 73 (66%) |
| **Age range** | Median (range), years | 64 (19-90) | 65 (29-84) | 61 (19-90) |
|  | <60 | 48 (37%) | 12 (31%) | 46 (42%) |
|  | 60+ | 83 (63%) | 27 (69%) | 64 (58%) |
| **Clinical subgroup** | Intraparenchymal | 57 (44%) | 14 (36%) | 47 (43%) |
|  | Imaging suspicious | 20 (15%) | 0 (0%) | 23 (21%) |
|  | Dural/ Pachymeningeal | 5 (4%) | 6 (15%) | NA |
|  | Leptomeningeal | 20 (15%) | 9 (23%) | 15 (14%) |
|  | Non-malignant control | 28 (21%) | 10 (26%) | 25 (23%) |
| **Primary disease** | Lung | 68 (52%) | 29 (74%) | 50 (45%) |
| **Primary disease** | Breast | 15 (11%) | NA | 15 (14%) |
|  | Melanoma | 8 (6%) | NA | 8 (7%) |
|  | Other | 12 (9%) | NA | 12 (11%) |
|  | Non-malignant control | 28 (21%) | 10 (26%) | 25 (23%) |

### Quantitative DIA-MS analysis of the plasma and CSF proteome of patients with CNS metastasis

We first performed unbiased LC-MS/MS by DIA-MS (see Methods) of cell-free CSF and undepleted plasma from a subset of patients with CNS metastases from NSCLC (N=28) and non-malignant controls (N=9). We initially focused on patients with NSCLC due to their high risk of CNS metastasis progression and incidence proportion at our institute. Proteomics was performed on 200-400 µL of CSF and less than 200 µL of plasma. After tryptic digestion, 2 µg of resulting peptides were analyzed using DIA-MS. DIA data were processed using the directDIA+ workflow in Spectronaut 19 ^40^, and batch effects across MS runs were corrected. Overall, we identified 3,286 proteins at a protein-level FDR < 1%; on average, 1951 and 528 proteins were quantified in CSF and plasma samples, respectively (**Fig. 1C, D**). Batch replicates showed high technical reproducibility, with Pearson correlation coefficients ranging from 0.93 to 0.97 in both CSF (**Fig. S1A**) and plasma (**Fig. S1B**). Proteins with values in more than 70% of samples in at least one clinical group within each biofluid were retained, followed by imputation of remaining missing values. This resulted in 2,028 and 470 proteins for downstream analysis of CSF and plasma, respectively, with 454 proteins quantified in both CSF and plasma.

### The CSF proteome stratifies brain and leptomeningeal metastasis

Hierarchical clustering of samples based on the detected CSF proteins consistently stratifies malignant from nonmalignant control cases (**Fig. 2A**). Because biological age and sex may affect protein abundance in the CSF, we performed a multivariate linear modeling of the CSF proteome with sex and age as covariates. This showed significant upregulation of 393 proteins in the CSF of CNS metastases as compared to non-malignant controls (FDR<0.05 and |log2 fold change| > 0.5; **Table S1**). Proteins that are over-represented in CNS metastases relative to the background set of all proteins detected in the CSF show enrichment for pathways related to metabolic processes, cytoskeletal organization, oxidative stress, and interferon response (**Fig. S2A**).

**Figure 2.**
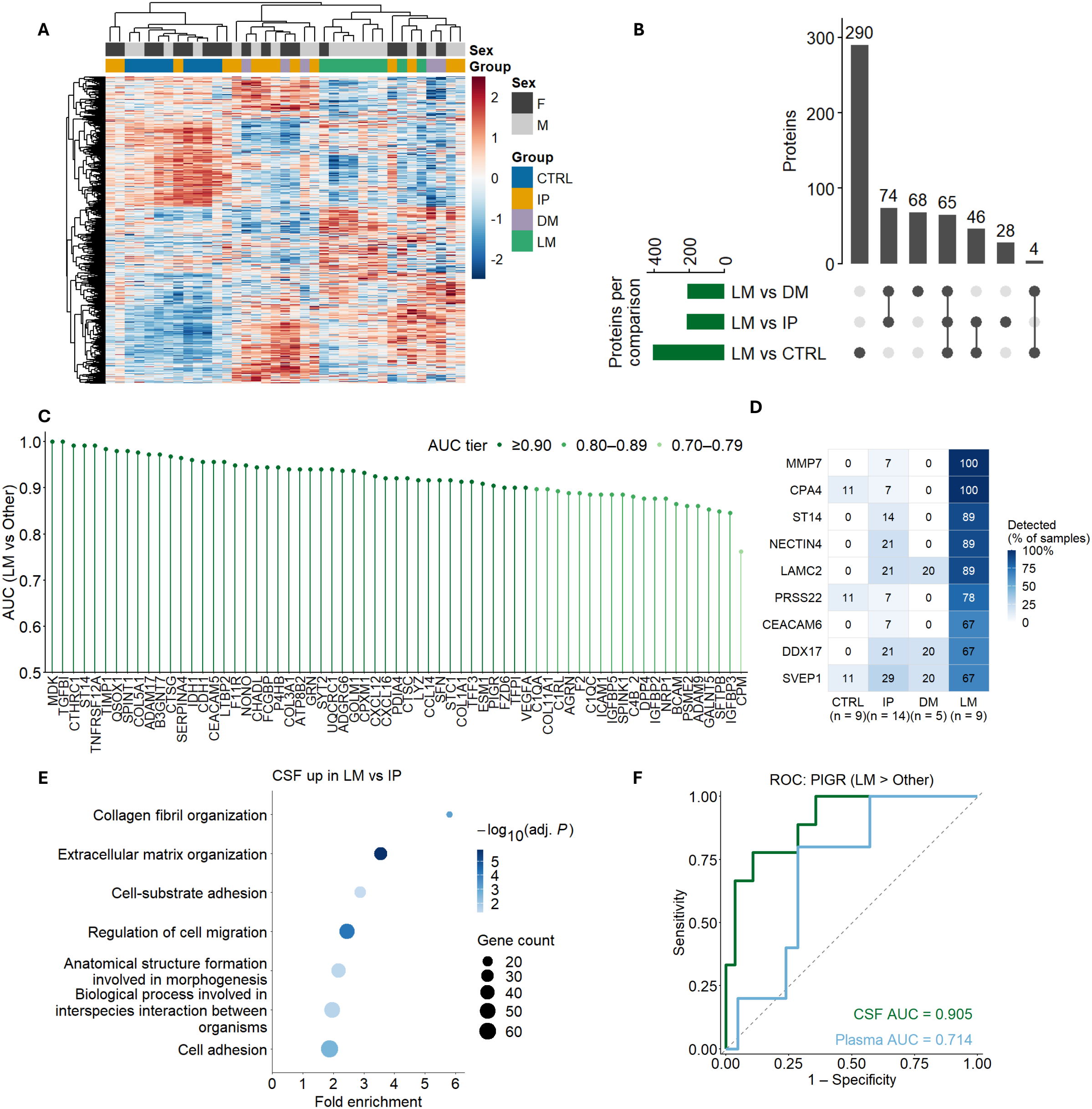
Analysis of the global CSF proteome via DIA-MS identifies LM-specific proteins. **A:** Unsupervised hierarchical clustering of all proteins consistently detected via DIA-MS in the CSF of patients from the indicated CNS metastases (IP, N=28; DM, N=5,; LM, N=9) or non-malignant controls (CTRL, N=9). Values for each protein were z-score normalized across patients. Correlation distance clustering was performed. **B:** Upset plot showing the proteins specifically upregulated in LM CSF compared to each other comparison following age- and sex-adjusted multivariate linear analysis. FDR < 0.05 and |fold change| > 1.5. **C:** Area under the curve (AUC) values for ability of the indicated proteins to distinguish LM positive (N=9) from non-LM cases (N=28). The 65 overlapping proteins common to all comparisons in (B) are shown. **D:** Frequency heatmap plot for proteins detected at high frequency (> 2/3 of cases) in patients with LM but in fewer than 1/3 of cases in any other group. **E**: Pathway analysis showing GO Biological Processes pathways enriched in the CSF of LM versus IP cases. **F:** Receiver operating characteristic (ROC) curve showing discriminatory ability for CSF and plasma levels of PIGR for LM > other.

Based on hierarchical clustering and principal component analysis of malignant CSF samples, the CSF proteomes of IP and DM were similar while the CSF of patients with LM was more distinctive (**Fig. 2A**). Multivariate linear modeling revealed 65 proteins to be significantly upregulated in the CSF of patients with LM compared to every other group (**Fig. 2B, Table S2**). We next assessed these LM-elevated CSF proteins by area under the curve (AUC) analysis for their predictive value. The top LM-enriched targets showed AUC values >0.95 and included midkine (MDK), transforming growth factor beta–induced protein ig-h3 (TGFBI), and collagen triple helix repeat containing 1 (CTHRC1) (**Fig. 2C)**. Moreover, by filtering the data for absolute protein detection rate, an additional 9 LM-specific proteins were detected in >2/3 of LM in less than 1/3 of samples in every other group. (**Fig. 2D**). Pathway analysis of the 213 proteins significantly upregulated in LM patient CSF compared to the CSF of patients with IP metastases showed upregulation of collagen fibril and extracellular matrix organization, cell-substrate adhesion, and cell migration (**Fig. 2E**).

In contrast to the CSF proteome, DIA-MS of plasma did not show a clear distinction of CNS metastasis subtypes via hierarchical clustering or principal components analysis (**Fig. S2B, C, D**). Moreover, linear modeling comparing the plasma proteome across CNS metastasis groups showed that there were relatively few proteins significantly different across groups following multiple testing correction (**Fig. S2E, Table S3**). We performed a targeted analysis of proteins upregulated in the CSF of patients with LM to assess their concordance with plasma levels. Of the 65 CSF proteins significantly elevated in LM patients compared to all other groups, 21 were also detected in the plasma of patients with CNS metastases. Interestingly, the expression patterns of the plasma proteins varied in comparison to the CSF. For example, both CSF and plasma levels of the polymeric immunoglobulin receptor (PIGR) are concordantly elevated in cases with a diagnosis of LM (**Fig. 2F**). In contrast, the levels of other proteins were highly discordant between plasma and CSF pattens across clinical groups. This includes tissue inhibitor of metalloproteinases 1; TIMP1) which is elevated in CSF but decreased in paired plasma (**Fig. S2E)** of patients with LM.

Altogether, these data demonstrate that DIA-MS is well-suited to identify soluble proteins from liquid biopsies of patients with CNS metastasis and that relative to plasma, the CSF provides an enriched source of potential LM markers.

### Targeted Luminex analysis validates diagnostic targets for LM

To extend our findings, we measured soluble proteins from the CSF using targeted antibody-based Luminex assays, as these enable absolute quantification of low-abundance analytes of interest and are amenable to clinical compliance ^41,42^. We utilized both predefined and custom multiplex Luminex assays that cover immune-regulatory, ECM-modulatory, growth, and neurotrophic factors (N=121 proteins). Importantly, we applied Luminex to CSF from a larger cohort of 110 unique patients, 103 of whom had matched plasma collected at the time of CSF draw. This cohort included a wider variety of primary solid tumor types, including lung cancer, breast cancer, and melanoma. We also expanded the non-malignant cases to include healthy subjects, patients with CSF leak, and patients with normal pressure hydrocephalus (NPH). Of the 110 unique CSF samples, 20 were also analyzed via DIA-MS, making this a largely independent targeted cohort. Due to the observation that the CSF and plasma proteomes of IP and DM do not significantly differ, we focused our analysis on IP (with no clinical indication of LM), LM (CSF cytology positive at the time of sample collection), and non-malignant controls.

In the CSF, 91 analytes passed batch-to-batch stability and minimum quantitation thresholds across clinical subgroups (**Table S4**). In the plasma, 78 analytes passed these quality control metrics (**Table S5**). Consistent with the DIA-MS analysis, hierarchical clustering of levels of CSF proteins successfully distinguished patients with LM from those with IP or non-malignant controls (**Fig. 3A**). Multivariate analysis identified 13 proteins that are upregulated in LM CSF compared to both IP and non-malignant control samples (FDR<0.05; **Fig. 3B and Table S4**). AUC analysis shows that top CSF targets accurately identified LM among all samples profiled (**Fig. 3C).**

**Figure 3.**
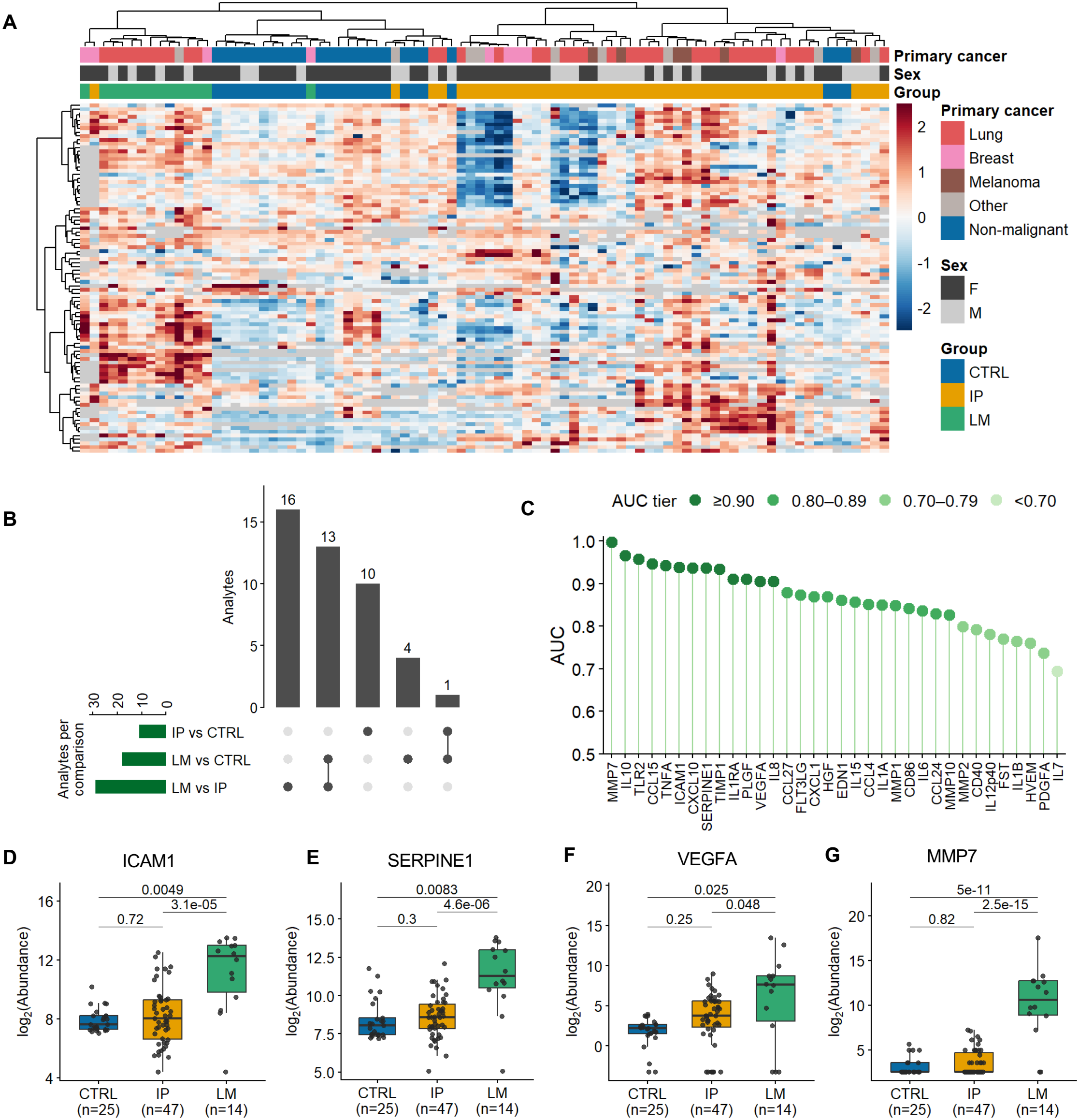
Targeted Luminex profiling validates CSF proteins as markers of LM. **A:** Unsupervised hierarchical clustering of all proteins consistently detected via Luminex in the CSF of patients with varying subtypes of CNS metastases (N=61) as well as non-malignant controls (N=25). Values for each protein were z-score normalized across patients. Correlation distance clustering was performed. **B:** Upset plot of the proteins differentially upregulated across clinical comparisons; Age- and sex-adjusted multivariate analysis with Benjamini Hochberg multiple testing correction. FDR < 0.05 and |fold change| > 1.5. **C:** AUC values for top proteins distinguishing LM positive (N=14) from IP (N=47) and control samples (N=25). **D-G:** Relative protein levels based on Luminex assay were plotted for proteins that are upregulated in LM cases and corroborated across both Luminex and DIA-MS methods. Normalized abundance levels calculated to adjust for batch effects. ***=p<0.001. P-values by age- and sex-adjusted linear modeling, with Benjamini-Hochberg correction.

Of the 91 CSF analytes that passed quality control thresholds in the Luminex analysis, 21 were also quantified in the DIA-MS experiment. As expected, the targeted Luminex assay showed improved sensitivity for low-abundance proteins compared to DIA-MS (**Fig. S3A**). Those proteins quantified via Luminex that were also detected via DIA-MS had a median absolute abundance of 1060pg/ml (interquartile range 72–7813). In contrast, the proteins reliably quantified via Luminex that were undetected via DIA-MS in CSF had a mean absolute abundance of 8.1 pg/ml (range, interquartile range 3.1-62). This highlights the complementary capacity of the targeted Luminex panels to quantify analytes that were below the LC-MS/MS limit of detection. For the proteins that were detected by both methods, we assessed their concordance as markers of LM. Of this overlapping subset of 21 proteins, 15 showed a consistent expression pattern in LM versus non-malignant samples (i.e., up- or down-regulated in both Luminex and LC-MS/MS). Three of these targets (ICAM1, SERPINE1, and VEGFA) were validated via Luminex to be upregulated following multivariate analysis in patients with LM compared to both controls and IP cases (**Fig. 3D-F**). Furthermore, matrix metalloproteinase 7 (MMP7), specifically detected in LM cases by LC-MS (**Fig. 2D**), was also upregulated in the Luminex dataset and showed low abundance and lower rate of absolute detection in the control and IP groups (**Fig. 3G**), consistent with the LC-MS analysis.

Hierarchical clustering of the targeted plasma protein measurements showed some separation between malignant and non-malignant samples (**Fig. S3B**). Multivariate analysis identified inflammatory proteins including interleukin 20 (IL20), interleukin 10 (IL10), glucocorticoid-induced TNF receptor ligand (GITRL), and cytotoxic T-lymphocyte-associated protein 4 (CTLA4) as upregulated in the malignant plasma samples (**Fig. S3C**). However, in contrast to the CSF data, the plasma analytes did not distinctly cluster LM from all other cases (**Fig. S3D, E**).

We conclude that specific CSF proteins can stratify LM positive (LM+) CNS metastases across cancer subtypes.

### A CSF protein signature correlates with LM subtypes and clinical outcome

Given the increasing diversity in outcomes for patients diagnosed with CNS metastases, identifying proteomic markers with prognostic utility is a key clinical goal. Notably, a subset of patients with CNS metastasis can present with negative CSF cytology, but with imaging features or symptoms that prompt them to be clinically indicated as having high risk for LM. These patients, sometimes referred to as having “imaging suspicious” (IS) disease or “Type 2 LM”, are difficult to diagnose and may have intermediate survival outcomes when compared to patients with IP alone or those with cytology-positive LM ^13,43^.

Accordingly, we assessed the levels of the 23 CSF proteins found to be elevated in LM patients in the Luminex assays with AUC >0.8 for detecting LM versus all other groups (referred to as the LM+ signature) using an independent cohort of cytology-negative IS cases (n=23; **Table S6**) (**Fig. 4A**). The median expression levels of LM+ proteins are higher in the cytology confirmed LM cases compared to IS or IP cases (**Fig. 4B**). Also, because these patients are more likely to undergo lumbar puncture (LP) than patients with IP alone, we were able to perform a cross-group comparison using lumbar CSF sources in order to control for draw site. Notably, based on hierarchical clustering using all LM+ signature proteins, a subset of the IS cases cluster more closely with cytology confirmed LM cases, and these are enriched for patients that eventually go on to develop confirmed LM (**Fig. 4C, denoted as asterisks**).

**Figure 4.**
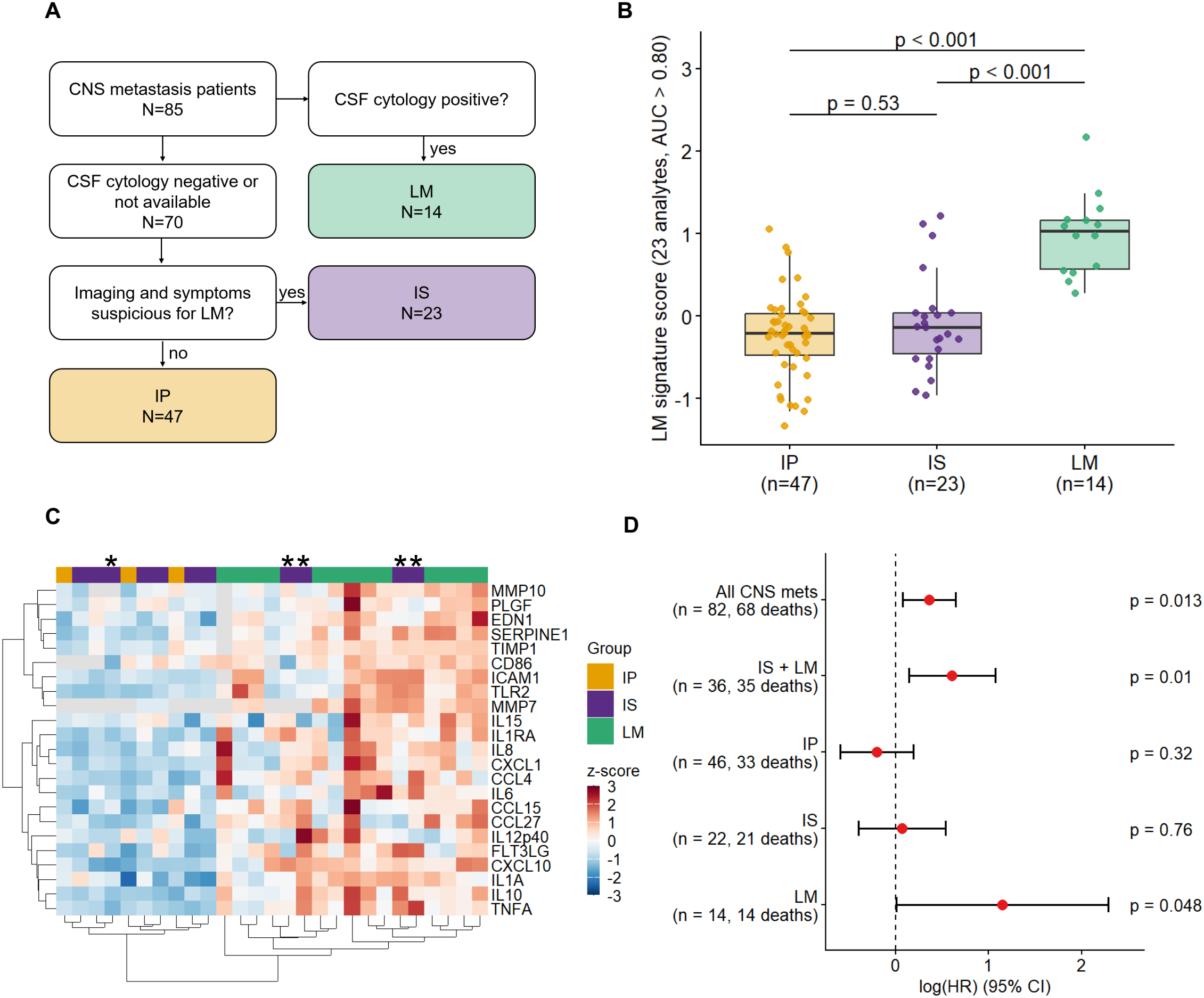
Assessing the LM+ signature proteins in the CSF of cytology-negative patients with imaging suspicion of LM. **A:** Flow chart for differentiating patients with LM versus IS. **B:** The Luminex LM+ signature consisted of analytes with an AUC >0.8 for comparison to both IP and non-malignant control CSF samples. Each analyte was z-scored across samples, and for each patient, a mean z-score for the signature analytes was established. Plotted are the mean unweighted LM+ signature score for patients with IP, IS, or LM. P-values by pairwise Wilcoxon rank-sum test with Benjamini-Hochberg multiple testing correction. **C:** Unsupervised hierarchical clustering of patients with CSF draws from lumbar sources, based on quantification of the LM+ signature proteins. IP, N=3; IS, N=11; LM, N=12.. Values are z-scored across samples shown, with samples and analytes clustered using Euclidean distance and Ward’s linkage. Asterisk denotes IS patients that went on to develop cytology confirmed LM. **D:** Forest plot showing association of the LM+ signature score with overall survival. Overall survival from CSF collection was assessed in days, with patients alive at last follow-up censored at the time of review. Log hazard ratios, per 1-SD increase in signature score, are reported with 95% confidence intervals. Cox proportional hazards model was run, adjusting for age and sex, and p-values were calculated using Wald tests.

Finally, we confirmed if the LM+ signature proteins associated with patient outcome, with overall survival determined from the time of sample draw. We applied a median-normalized unweighted signature of the 23 CSF LM+ signature proteins to the IP only or LM/IS patients separately. While the LM+ signature did not correlate with OS in the IP cases, it was significantly associated with poor overall survival in patients with IS and/or LM by Kaplan-Meier analysis **(Fig. S4A)** and Cox proportional hazards modeling adjusting for age and sex as co-variates (**Fig. 4D**). For patients with high levels of the LM+ signature, mean overall survival was 169 days, whereas patients with low levels of the signature proteins had a mean overall survival of 548 days. Several LM+ signature proteins, including SERPINE1, were significantly associated with poor overall survival on their own (**Fig. S4B**).

We conclude that patients with LM are clinically heterogenous and levels of expression of specific proteins in the CSF can be associated with clinical outcome.

### Measuring protein markers in longitudinal CSF biopsies

Finally, we assessed the LM+ signature across CSF samples that were serially collected prior to or after the onset of LM according to clinical chart review. We focused on the LM+ proteins identified via Luminex to prioritize those most easily amenable to potential clinical translation. Three patients with NSCLC had paired CSF draws at these timepoints. Several LM+ signature proteins were increased in CSF at the time of LM diagnosis as compared to paired pre-LM samples (**Table S7**). These include TIMP1 (p=0.0037, **Fig. 5A**) and TLR2 (p=0.032, **Fig. 5B**), which were confirmed to be elevated in LM patients by LC-MS as well as Luminex methods. SERPINE1 was elevated from baseline in all three serial samples at the time of LM, but the paired analysis did not reach statistical significance (p=0.077, **Fig. 5C**). Two other longitudinal cases were similarly analyzed via DIA-MS. In both of these patients, the levels of the 65 LM-specific proteins identified via DIA-MS were significantly elevated at the time of LM progression (**Fig. S5A, B**). Additionally, levels of MMP7 went from undetected to detected in both cases (**Fig. S5C, D**). Thus, the global proteome, as assayed via DIA-MS, can also capture clinical features of LM progression.

**Figure 5.**
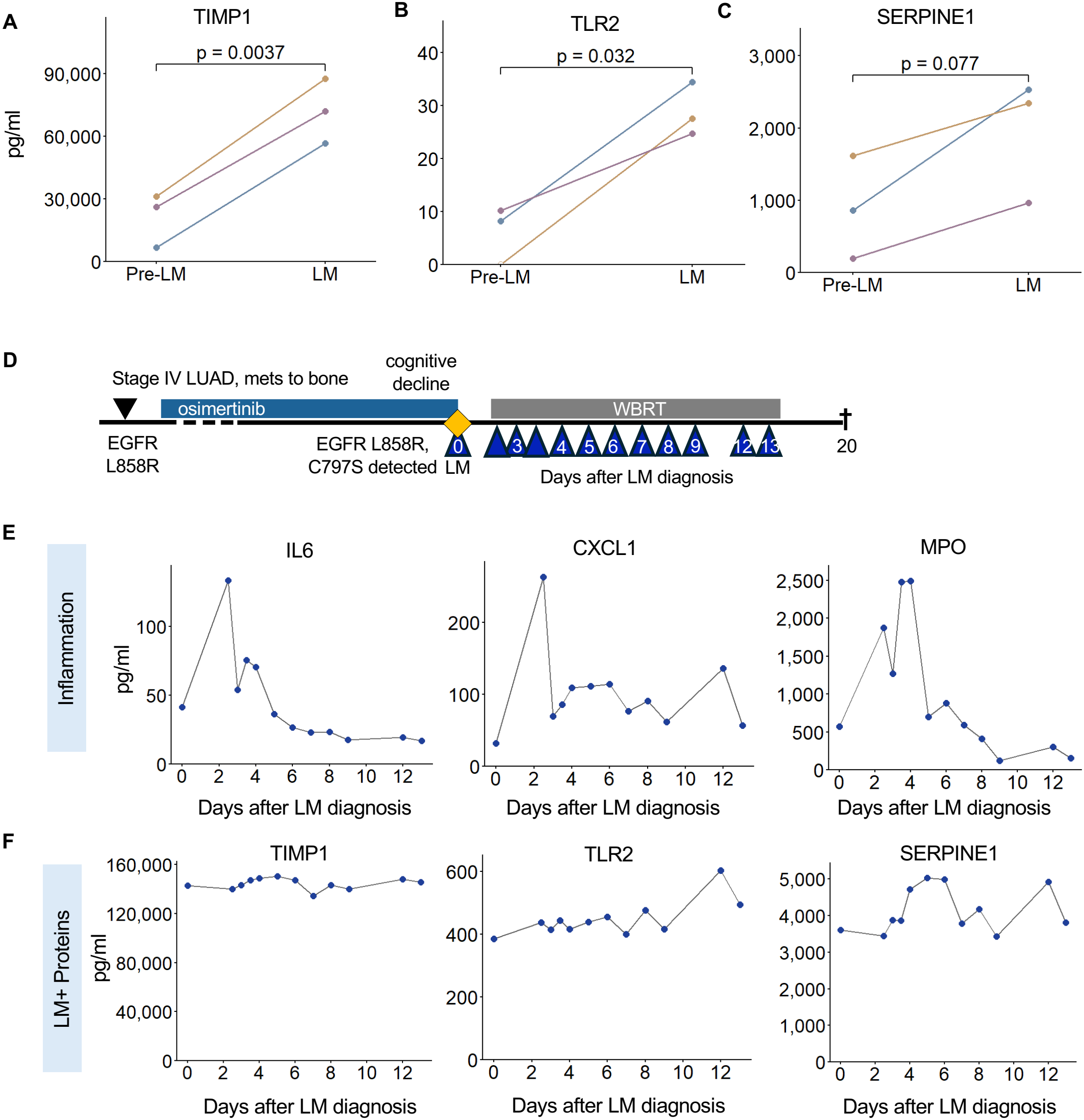
LM+ signature proteins levels across longitudinal CSF biopsies. **A-C:** The indicated proteins were measured by Luminex across paired CSF samples from 3 patients with repeat CSF draws. Pre-LM: CSF collected before evidence of LM. LM: CSF collected at the time of cytology-confirmed LM. P values by paired t-test. **D:** Schematic overview of clinical time course for patient 095. Time of LM diagnosis is demarcated by a yellow diamond. Times of CSF collections are demarcated by blue arrows. **E:** Absolute quantification in pg/ml of representative pro-inflammatory proteins across serial draws for patient 095. **F:** Absolute quantification in pg/ml of selected LM+ signature proteins across serial draws for patient 095.

Finally, we sought to assess the stability of the LM+ protein markers in the setting of repeated draws over the course of treatment in a representative case. Patient 095 was diagnosed with stage IV lung adenocarcinoma harboring an EGFR L858R mutation and treated with the EGFR inhibitor osimertinib. This patient was diagnosed with cytology-positive LM at the time of acquired resistance to osimertinib treatment. After cessation of osimertinib, the patient underwent whole-brain radiation therapy (WBRT), during which 11 further CSF samples were collected from a lumbar drain, placed for LM-induced hydrocephalus, over 13 days. The patient did not respond to WBRT and deceased shortly thereafter (**Fig. 5D**). Analysis of serial samples showed an acute induction of inflammatory markers, including interleukin-6, the neutrophil recruitment factor C-X-C motif chemokine ligand 1 (CXCL1), and the myeloid-lineage enzyme myeloperoxidase (MPO) at the onset of WBRT (**Fig. 5E**). This is consistent with transient inflammatory responses associated with WBRT ^44^. In contrast, multiple LM+ signature proteins involved in ECM and cell adhesion, including SERPINE1, TIMP1, and ICAM1, show sustained elevation at the initial CSF draw as well as over the course of WBRT (**Fig. 5F**). In summary, we have identified specific subsets of protein markers which can be robustly measured across longitudinal CSF samples.

## Discussion

CNS metastases show substantial heterogeneity in their clinical presentation and progression ^45^. Moreover, as systemic and local therapies extend the survival of patients with solid cancers, the incidence of LM is expected to increase. But unfortunately, very little is understood about the mechanisms underlying CNS progression, and the diagnosis of LM is imprecise due to the limited sensitivity of neuroimaging and cytopathology. Prior studies have demonstrated the potential diagnostic and prognostic utility of ctDNA mutation detection from the CSF of patients with brain metastasis and LM ^27^. Likewise, proteomic analysis of human CSF has been performed across a number of non-malignant conditions ^46^. However, to our knowledge, there are no studies that have applied DIA-LC/MS to compare the paired CSF and plasma proteomes of patients with varying subtypes of CNS metastasis. Notably, while the normal CSF is relatively sparse in metabolites and proteins, the CSF of patients with various diseases is enriched for soluble proteins ^47,48^. The CSF flows from the ventricles into the subarachnoid space, exchanging with the brain interstitial fluid along perivascular spaces ^49,50^ and therefore may capture proteins secreted by the brain tumor microenvironment. Consistently, we identified proteomic signatures in the CSF which distinguish brain metastatic tumors from non-malignant control samples. A subset of these proteins could further stratify patients with LM from those with brain metastasis only or dural metastasis. With a few exceptions, the plasma levels of these proteins were either undetected, discordant, or poor indicators of CNS malignancies. The more limited peptide coverage in plasma could be due to the over-representation of high-abundance proteins (e.g. albumin, immunoglobulins) ^51^. Alternatively, this may reflect unique compositions of the systemic versus CNS secretomes and further confounded by systemic disease elsewhere in these patients. The CSF of patients with LM was particularly enriched in glycoproteins and cytokines, suggesting significant remodeling of the meningeal extracellular matrix, immune contexture, or disruption of the blood–CSF barrier during LM progression ^52^.

The proteomic data also showed substantial heterogeneity within patients with LM. These findings are relevant to the recent EANO–ESMO recommendations for diagnosing and treating LM ^43^. These guidelines subclassify LM by CSF cytology (type I: tumor cells confirmed in the CSF, versus type II, diagnosed on clinical and neuroimaging findings) and by MRI patterns (linear, nodular, both, or no MRI abnormalities). Importantly, we validated many of the candidate proteins with targeted Luminex assays using only a small volume of CSF. Such assays may be amenable to Clinical Laboratory Improvement Amendments (CLIA) certification and could help refine LM diagnoses. In particular, for cytology-negative (type II) or IS disease, serial CSF testing could support longitudinal surveillance that may enable early intervention for LM which may improve clinical outcomes ^53^. Notably, several antibody-drug conjugates (ADCs) such as datopotamab deruxtecan (Dato-DXd) and Trastuzumab deruxtecan (T-DXd), have shown promising CNS activity in patients with breast cancer brain metastases and LMD ^54,55^. These and other emerging ADCs can target cell-surface proteins which are expressed on tumor cells and could be shed into biofluids such as CSF. Also, proton therapy has shown promise in treating LM ^56,57^, but the levels of certain cytokines in the CSF may limit responses to radiological interventions ^58^. CSF proteomics via DIA-MS could therefore help identify minimally invasive predictive biomarkers of systemic or localized therapies.

Our study has several limitations. First, it was a single-institution study with a modest sample size, and our findings need to be validated in independent observational cohorts. Second, DIA-MS yields relative rather than absolute protein abundance, and Luminex immunoassays depend on the specificity of the antibodies used. Targeted mass spectrometry, such as parallel or multiple reaction monitoring with stable isotope-labeled standards, may be better suited to measuring the absolute abundance of specific proteins. Moreover protein levels cut-offs will need to be validated for clinical implementation. Third, CSF fluid dynamics, sampling site (lumbar versus ventricular), and blood–CSF barrier integrity can independently influence CSF protein levels ^59,60^. These confounders notwithstanding, we identified several putative biomarkers of LM when we restricted our analysis to CSF obtained by lumbar puncture. Fourth, we did not analyze the proteome of matched tumor tissue or malignant cells. Further integration of tissue or single-cell data may reveal the cellular source of these soluble proteins, which may include malignant or stromal cells. In summary, our findings demonstrate that the levels of specific CSF proteins may complement cytopathological and imaging modalities to improve LM detection. The integration of CSF proteomics could thus enable earlier therapeutic intervention and patient selection for clinical trials.

## Materials and Methods

### Patient population

Patients undergoing therapeutic craniotomy for suspected brain metastasis at Yale New Haven Hospital (YNHH) were recruited for tissue, CSF, and blood biospecimen sample collection. Furthermore, patients undergoing lumbar puncture or lumbar drain for diagnosis or treatment of suspected leptomeningeal metastasis were recruited for CSF and blood collection. Samples with moderate or severe hemolysis were excluded from further use. For inclusion in the LC-MS study, participants were required to have histologically confirmed lung adenocarcinoma or NSCLC brain metastasis and sufficient resection tissue available for histological review. Specimen use in this study was approved by the Institutional Review Board of YNHH (Protocol: 2000023741). Comprehensive clinical information was collected for all patients including demographic, radiopathologic, and treatment information.

### Clinical evaluation of CNS metastasis subtypes

Patients with intraparenchymal metastases were identified via radiographic assessment and, where available, confirmation of tumor cellularity following biopsy or resection. Patients for whom a primary tumor type could not be established were excluded. Cases with sufficient available tissue were evaluated for invasion into the dura via expert review by a board-certified pathologist of hematoxylin and eosin-stained sections. Patients with confirmed positive CSF-cytology were considered to have leptomeningeal disease (LMD). Patients with negative CSF cytology, or no available CSF cytology, who had MRI findings and symptom presentation concerning for LMD were indicated as imaging suspicious (IS).

### Tissue, CSF, and plasma sample collection

CSF samples were collected at time of surgery either via cannulation of a lateral ventricle or from an accessible adjacent subarachnoid cistern prior to tumor resection. Additional CSF samples were collected via Ommaya reservoir, lumbar puncture, or lumbar drain. All CSF samples were centrifuged immediately after collection at 1,000 x g for 15 minutes, and the supernatants aliquoted and stored at −80°C. Peripheral blood samples were collected in EDTA tubes, centrifuged at 1,000 x g for 15 minutes to extract plasma and buffy coat fraction, aliquoted and stored at −80°C.

### Protein extraction and digestion

CSF and plasma samples were centrifuged at 15,000 g for 30 min at 4 °C to remove insoluble material. Protein concentrations in the supernatants were measured with the Bio-Rad protein assay dye (BioRad, cat n. 5000006). Plasma samples were diluted with 10 M urea/100 mM ammonium bicarbonate before processing. All samples were reduced with DTT at a final concentration of 10 mM at 56 °C for 1 h, followed by alkylation with IAA at a final concentration of 20 mM in the dark at room temperature for 1 h. In-solution digestion was performed as described previously ^61,62^; plasma samples were further diluted tenfold with 100 mM ammonium bicarbonate before adding trypsin (1:20 enzyme-to-substrate ratio), while CSF samples were digested without dilution. Peptides were desalted using C18 spin columns (Ultra MicroSpin for CSF and MacroSpin for plasma; NEST Group INC.), and yields were quantified with a NanoDrop spectrophotometer (Thermo Scientific).

### Mass spectrometry measurements

For LC-MS analysis, 2 µg of peptides were injected as described previously ^61–63^. Separation was performed on an EASY-nLC 1200 system (Thermo Scientific) using a self-packed PicoFrit column (75 µm × 50 cm; New Objective) filled with ReproSil-Pur C18-Q resin (1.9 µm, 120 Å; Dr. Maisch GmbH). Peptides were eluted with a 150-min gradient from 4% to 37% buffer B (80% acetonitrile, 0.1% formic acid) in buffer A (0.1% formic acid in water) at 300 nl/min, with the column maintained at 60 °C (PRSO-V1 oven, Sonation GmbH). The eluate was analyzed on an Orbitrap Fusion Lumos Tribrid mass spectrometer (Thermo Scientific) equipped with a NanoFlex source (2000 V spray voltage, 275 °C capillary temperature). DIA-MS acquisition included one MS1 survey scan followed by 33 variable-window MS2 scans as previously reported ^64,65^. MS1 scans were acquired over 350–1650 m/z at 120,000 resolution (m/z 200) with an AGC target of 2.0E6 and maximum injection time of 50 ms. MS2 scans were collected at 30,000 resolution (m/z 200) with HCD (28% NCE), an AGC target of 1.5E6, and maximum injection time of 52 ms. The default precursor charge state was set to 2, and both MS1 and MS2 spectra were recorded in profile mode.

### Mass spectrometry data processing

Label-free data were analyzed in Spectronaut v19 using directDIA+ ^40^ against the human SwissProt database (20,399 entries, downloaded September 2022) with default settings ^66^. Trypsin/P was specified as the protease with up to two missed cleavages. Carbamidomethylation (C) was set as a fixed modification, while protein N-terminal acetylation and methionine oxidation were set as variable modifications. Quantification used the Top 3–6 best fragment ions per peptide. Q-value thresholds were 0.01 at the precursor and experiment-wide protein levels, and 0.05 for run-wise protein level. Quantification was performed at the MS2 level without cross-run normalization, using a maximum of three precursors per peptide and three peptides per protein. Data were exported as a protein pivot report with PG.ProteinGroups as identifiers and PG.Quantity as the quantification column.

### Data processing

The protein-level pivot report tables were processed as follows: any signal with intensity below 10 was removed, the data were log2-transformed and normalized using the limma::normalize.cyclic.loess() function ^67^. Since the LC-MS/MS data were acquired in two batches, batch effects were removed using the HarmonizR 7 ^68^ R package (algorithm = “limma”), and the batch replicates were averaged. Data were filtered based on valid values (at least 70% of values in at least one condition) and missing values were imputed using the rrcovNA::impSeq() function ^69^ for each biofluid separately. The imputation method was selected based on the NAguideR R package ^70^. This results in a dataset of 2028 unique proteins in CSF and 408 in plasma, which were used for statistical analysis.

### Luminex measurement

CSF and plasma aliquots were submitted to Eve Technologies for multiplex Luminex analysis. Pilot studies on high-volume samples were conducted to assess optimal dilution factors for each sample matrix. Sample concentration was assessed against a standard curve for each analyte and reported in pg/ml. Analytes were quantified using Luminex bead-based multiplex technology according to the manufacturer’s protocol. Panels included the Human Cytokine 69-plex, Human Angiogenesis 17-plex, Human Amyloid Beta Tau 4-plex, Human MMP 9-plex, Human TIMP 4-plex, Human Supplemental Biomarker 10-plex, a custom Human Immuno-Oncology-Checkpoint 16plex, and the Human Neuroscience 18-plex panels. Two separate batches were analyzed.

### Luminex data processing

The two Luminex batches were harmonized as follows. First, only analytes quantified in both batches were included for further analysis (N = 97). If multiple draws were available for the same patient, only the first draw was retained. Within-batch replicates of the same analyte were resolved by prioritizing measurements based on (i) the number of valid values and (ii), in the event of a tie, the higher mean intensity across samples. Values were log2-transformed, and analyte-specific batch-correction factors were calculated separately for each biofluid using patients included in both batches (N = 11 in CSF and N = 2 in plasma). Analytes were retained for correction if at least one valid matched pair was available. The correction factor was calculated as the median difference between matched Batch 1 and Batch 2 values and applied to Batch 2, resulting in 91 CSF and 78 plasma analytes integrated across the two batches. Missing values, representing concentrations below the detection limit of the assay, were imputed at half the lowest detected concentration detected for a given analyte prior to downstream statistical analysis.

### Statistical analysis

Statistical analysis was conducted with the limma ^71^ R package using its standard workflow of lmFit(), contrasts.fit(), and eBayes(). Multiple testing was adjusted with the Benjamini–Hochberg false discovery rate (FDR) method. Features were considered significantly regulated if they met the criteria of FDR < 0.05 and an absolute fold change greater than 1.5. Moderated log2 fold changes from the limma output were used for all downstream analyses.

### Survival analyses

For all patients with CNS metastasis, overall survival from the time of first CSF sample collection was assessed via clinical chart review. Overall survival was calculated as the difference in days between date of CSF collection and death. Surviving patients were censored at the time of chart review. Per-analyte associations with overall survival were assessed via Cox proportional hazards analysis, with normalized analyte concentration as the continuous predictor, and adjusted for age and sex. Multiple testing correction was performed via Benjamini-Hochberg FDR. The Luminex LM+ signature consisted of analytes with an AUC >0.8 for comparison to both parenchymal and non-malignant control CSF samples. Each analyte was z-scored across samples, and for each patient, a mean z-score for the signature analytes was established. Missing values were excluded from the signature score for a patient. Survival analyses and Kaplan-Meier plots were conducted using the “survival” and “survminer” packages in R. A log-rank test compared survival estimates across median split low- and high-signature groups.

## Data Availability

Processed mass spectrometry tables are available in Table S8. All mass spectrometry data will be made available from the corresponding authors upon request

## Supplementary Tables

Table S1: Multivariate analysis of DIA-MS for malignant vs non-malignant cases

Table S2: Multivariate analysis of DIA-MS CSF profiling across CNS metastasis subtypes

Table S3: Multivariate analysis of DIA-MS Plasma profiling across CNS metastasis subtypes

Table S4: Multivariate analysis of Luminex CSF analytes across CNS metastasis subtypes

Table S5: Multivariate analysis of Luminex Plasma analytes across CNS metastasis subtypes

Table S6: Clinical covariates and signature scores for imaging suspicious cases

Table S7: Luminex profiling of longitudinal case studies

Table S8: Processed DIA-MS CSF and plasma data

## Acknowledgements

This work was funded by the National Cancer Institute (NCI) and Department of Defense including: R01CA166376 (D.X.N.), P50CA196530 (D.X.N), HT9425-23-1-0603 (D.X.N.), F31CA287704 (S.E.K.) and donor funds to the Yale Cancer Center. Y.L. acknowledges support in part by a Developmental Research Program Grant from the Yale SPORE in Lung Cancer (P50 CA196530) and from the National Institute of General Medical Sciences (NIGMS, R35GM158073).

## Author Contributions

SEK and BS contributed to this work equally.

Conceptualization: SEK, VC, DXN

Methodology: BS, YD, YL

Investigation: SEK, BS, YD, AA, SC

Visualization: SEK, BS, DD

Data curation: AS, DD, AA, SC, VC

Resources: NB, VC

Funding acquisition: YL, DXN

Project administration: YL, DXN

Supervision: YL, DXN

Writing – original draft: SK, DXN

Writing – review & editing: SK, BS, YL, DXN

## Competing Interests

D.X.N. received research funding (unrelated to this work) from AstraZeneca Inc.

---

**Figure S1.**
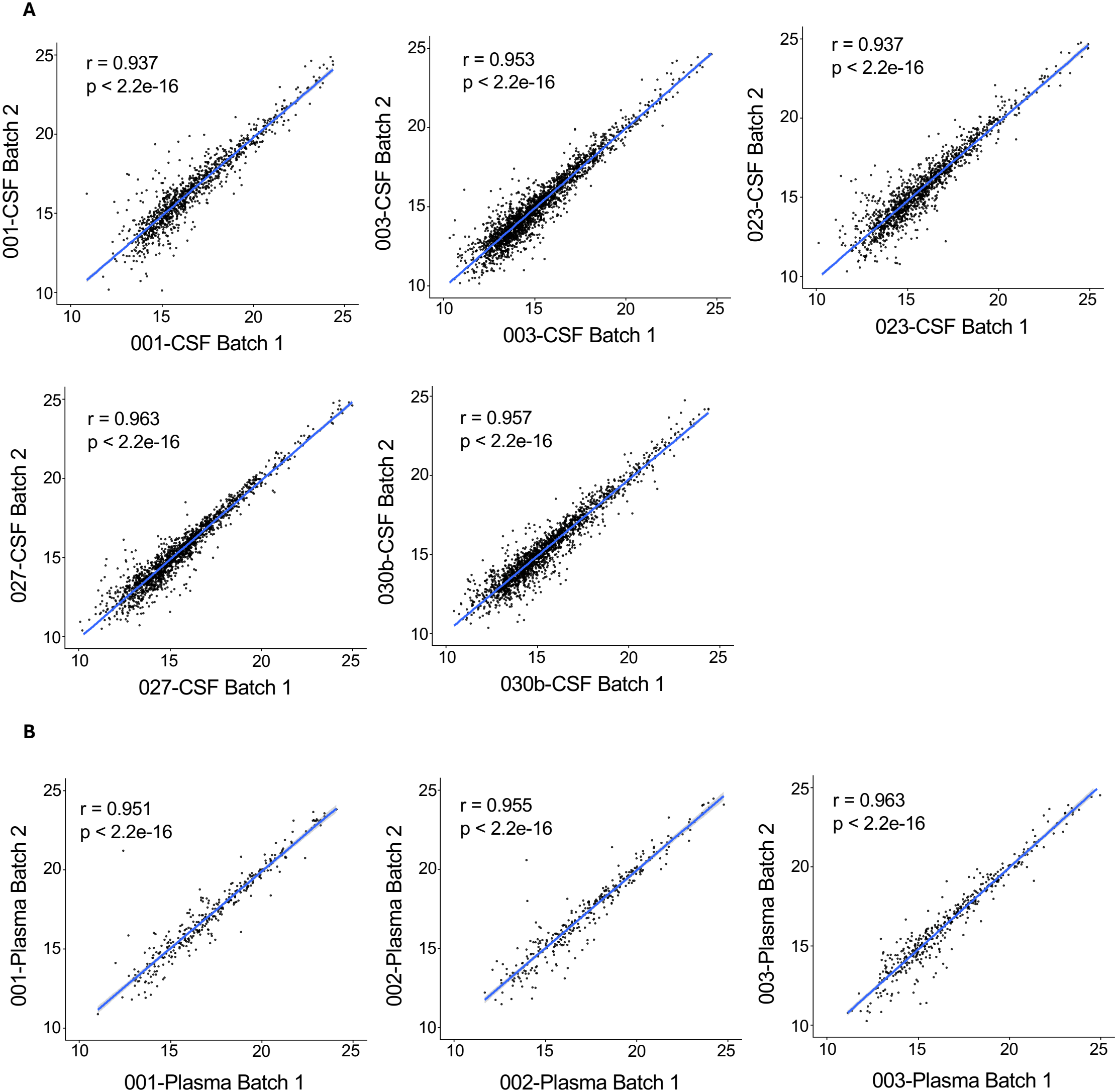
Quality control measures for DIA-MS analysis of CSF and plasma. **A:** Batch to batch correlation plots for the CSF of representative samples run in both batches (N=5). **B:** Batch to batch correlation plots for the plasma of representative samples run in both LC-MS batches (N=3). R and p-values by Pearson correlation.

**Figure S2.**
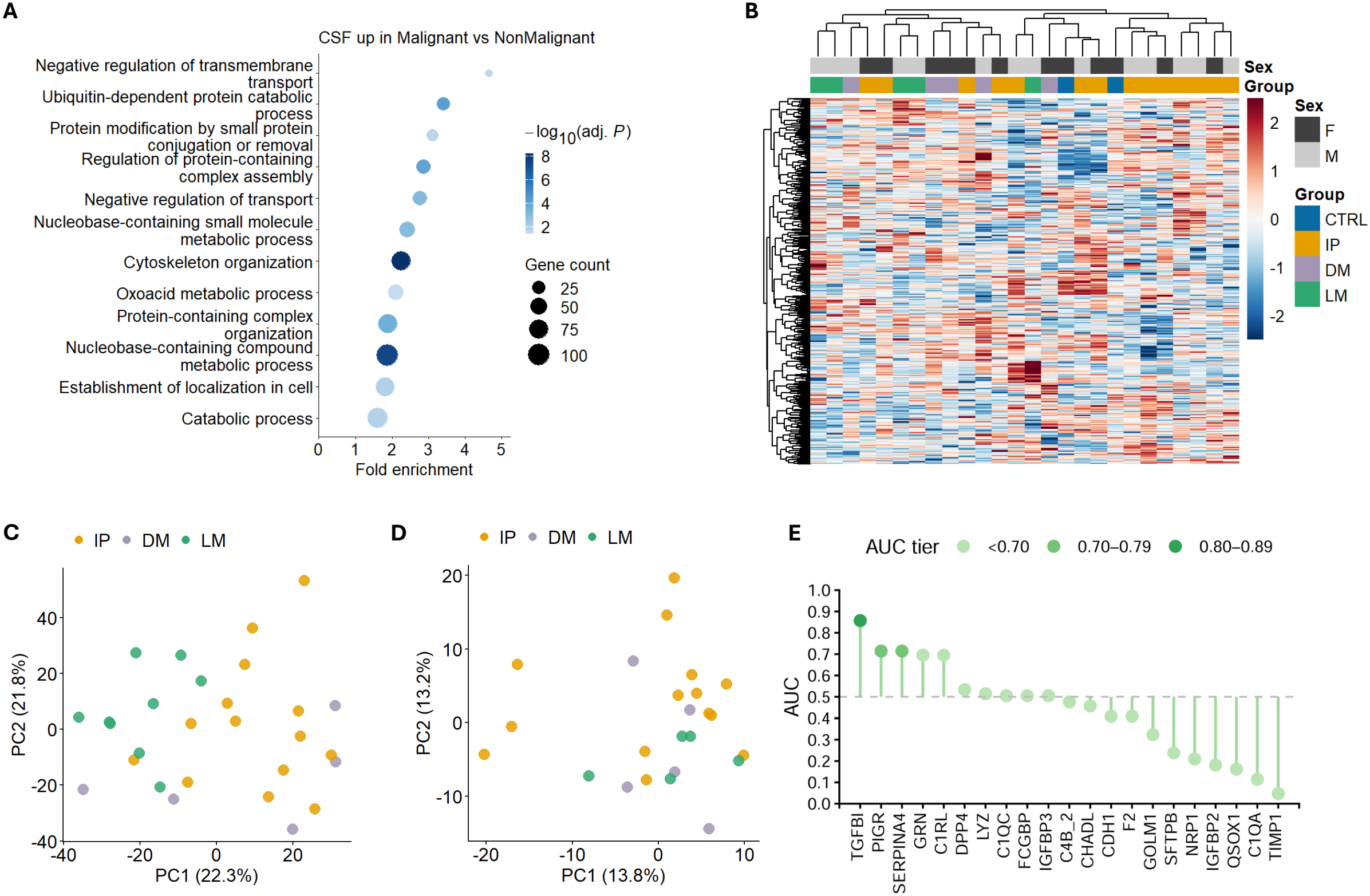
Association of plasma and CSF proteome as measured via DIA-MS. **A:** Pathway analysis showing GO Biological Processes pathways enriched in the proteins upregulated in malignant (N=28) versus non-malignant control (N=9) CSF samples. **B:** Unsupervised hierarchical clustering of plasma proteins in patients with varying subtypes of CNS metastases (IP, N=24; DM, N=14, DM; LM, N=5) or non-malignant controls (CTRL, N=2). **C:** Principal component analysis (PCA) plot of malignant CSF samples based on the CSF proteome. **D:** PCA plot of malignant plasma samples based on the plasma proteome. **E:** CSF LM specific proteins which were also detected in plasma samples were evaluated for their ability to correlate with LM based on plasma proteins levels by AUC.

**Figure S3.**
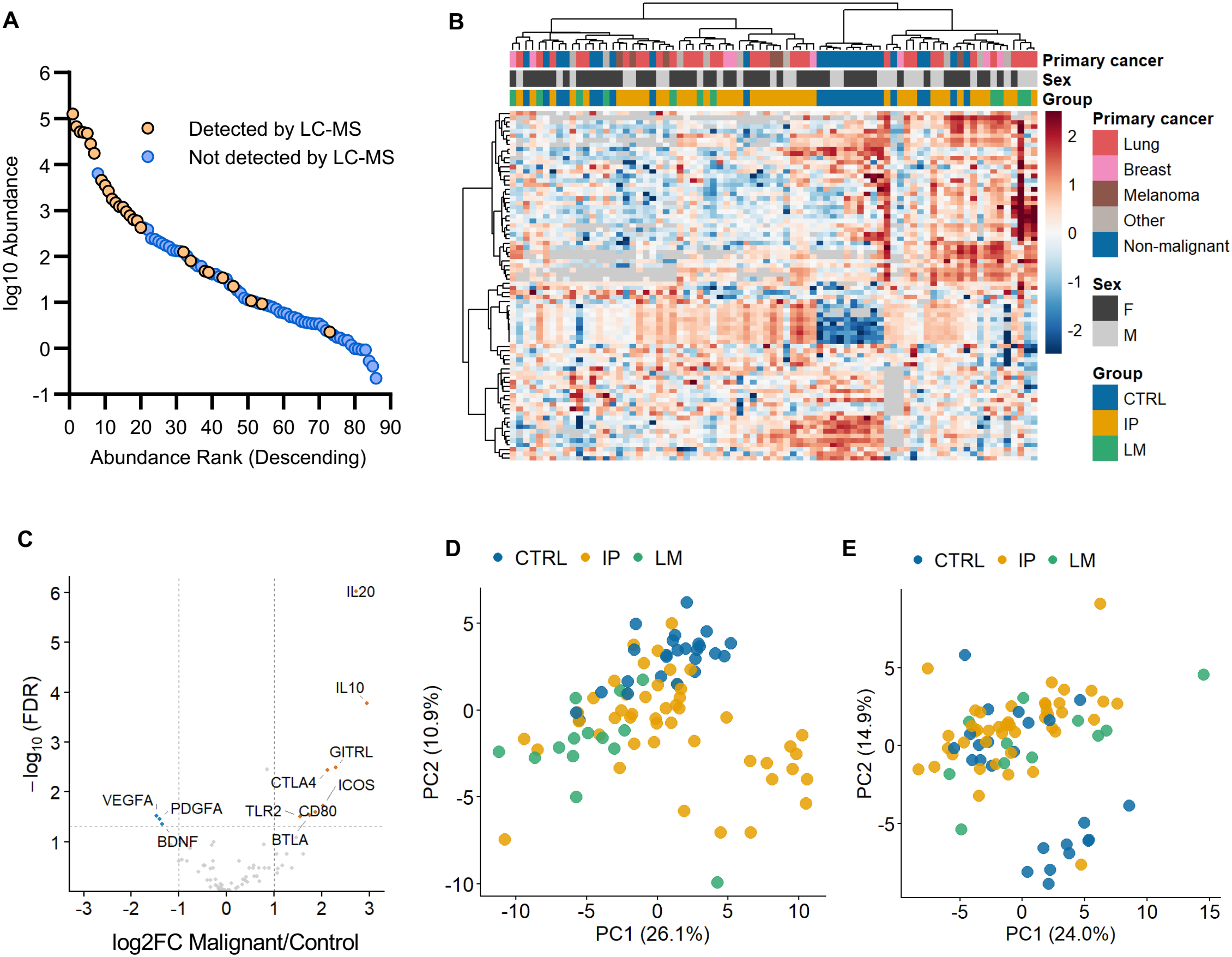
Targeted Luminex profiling comparing plasma to CSF. **A:** Sensitivity analysis showing unique proteins assayed via Luminex, sorted by median log10 absolute abundance. Individual analytes are color coded based on whether they were also detected via DIA-MS. **B:** Volcano plot showing differentially quantified plasma proteins between malignant (N=55) and nonmalignant controls (N=24) in the targeted Luminex panel. **B:** Unsupervised hierarchical clustering of all proteins detected via targeted Luminex in the plasma of patients with varying subtypes of CNS metastases (N=55) and non-malignant controls (N=24). **B:** PCA plot showing clustering of malignant CSF samples across CNS metastatic subtypes (IP, N=47; LM, N=14) and nonmalignant controls (CTRL, N=25) based on levels of proteins consistently detected across all CSF samples via Luminex. **C:** Volcano plot showing log2 fold change and –log10FDR for comparison analytes quantified in malignant versus non-malignant plasma samples. **D:** PCA plot showing clustering of malignant CSF samples across CNS metastatic subtypes (IP, N=47; LM N=14) and nonmalignant controls (CTRL, N=25) based on levels of proteins consistently detected across all CSF samples via Luminex. **E:** PCA plot showing clustering of malignant plasma samples across CNS metastatic subtypes (IP, N=44; LM, N=11) and nonmalignant controls (CTRL, N=24) based on quantification levels of proteins consistently detected across all plasma samples via Luminex.

**Figure S4.**
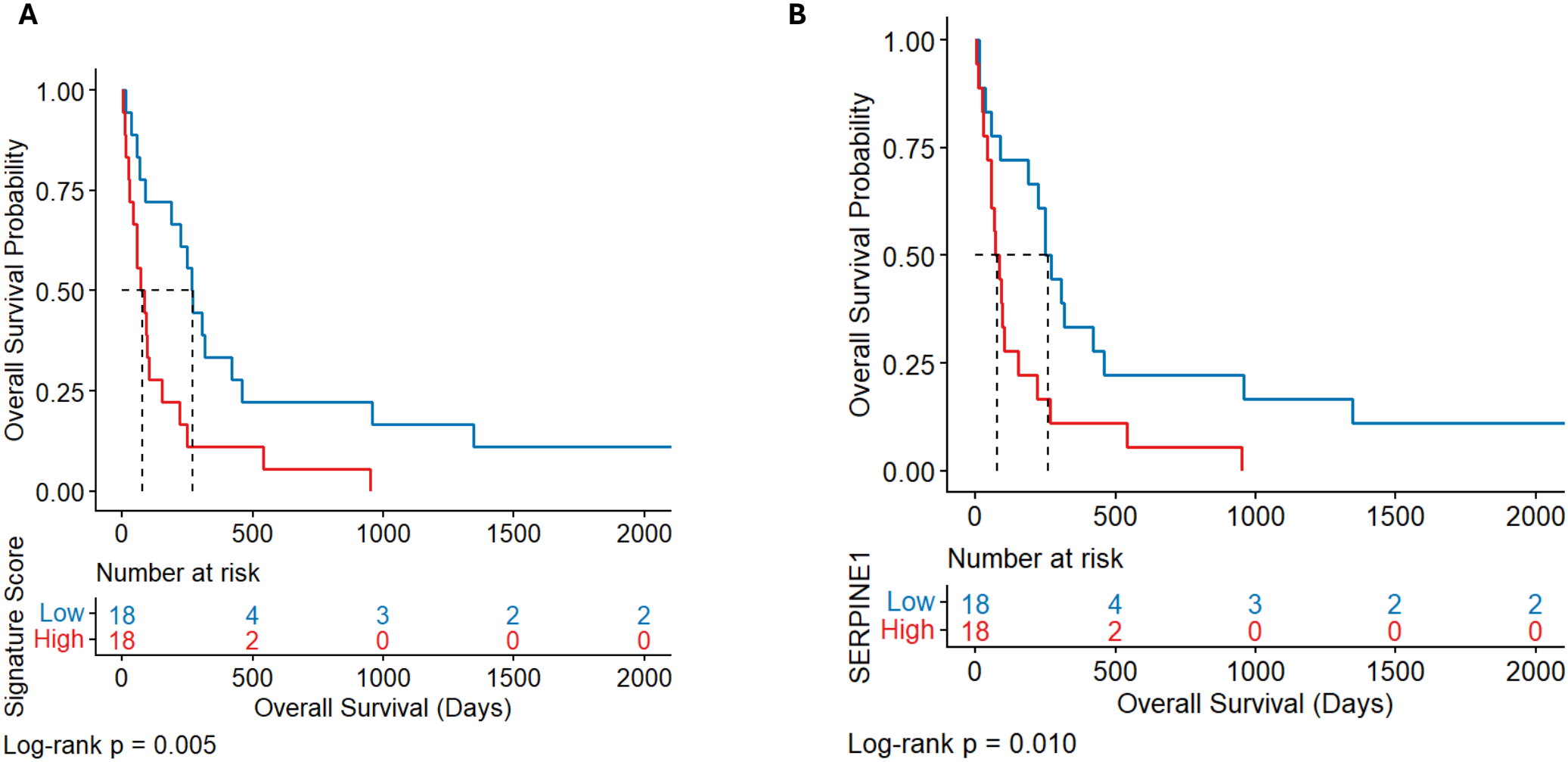
Associations of LM+ proteins with overall survival (OS) in patients with LM or IS. **A:** Kaplan-Meier estimates of OS in patients with IS or LM, stratified by median-split LM+ signature score. P-value by two-sided log-rank test. **B:** Kaplan-Meier estimates of OS in patients with IS or LM, stratified by median-split SERPINE1 expression. P-value by two-sided log-rank test.

**Figure S5.**
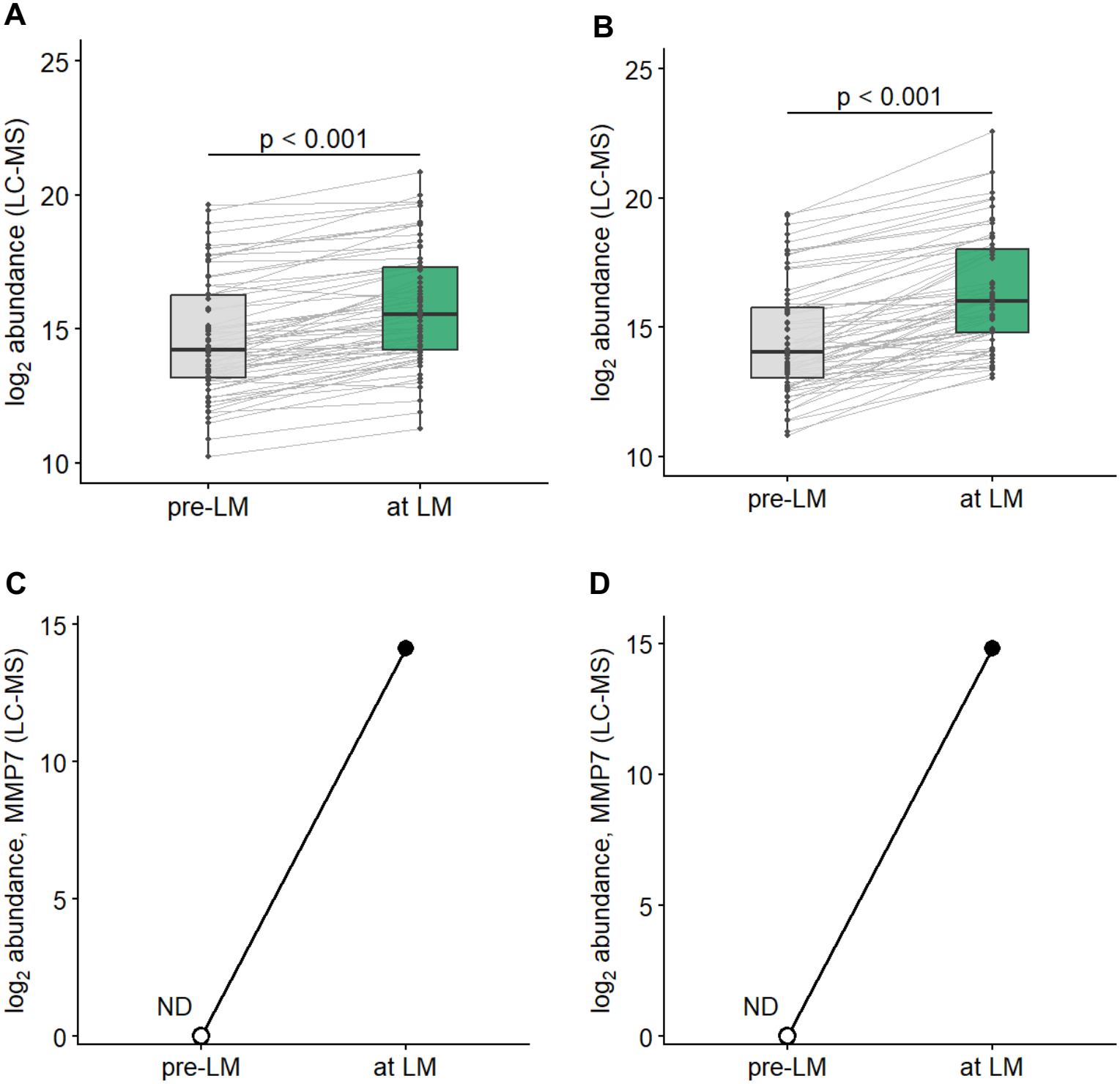
DIA-MS based validation of LM-associated proteins across longitudinal samples from Figure 5A.. **A,B:** Log2 CSF abundance by DIA-MS of the 65 LM-specific proteins (higher in LM than in IP, DM and CTRL; adjusted for age and sex, FDR < 0.05, |FC| > 1.5; Figure 2) in patient 030 (A) and patient 015 (B) with CSF collected before and at LM diagnosis. P-values via paired t-test across proteins. **C,D:** Log2 abundance of MMP7 in patient 030 (C) and patient 015 (D) with repeat draws before LM diagnosis and at LM diagnosis.

## Notes

### Author Declarations

Specimen use in this study was approved by the Institutional Review Board of Yale New Haven Hospital (Protocol: 2000023741)

